# Long-Term Wildfire Smoke Exposure and Survival After Heart Transplantation

**DOI:** 10.64898/2026.12.14.26370430

**Authors:** Xin Meng, Lingzhi Chu, Siqi Zhang, Andrew Y. Chang, Kai Chen, Lavanya Bellumkonda

## Abstract

**Background:** Heart transplant recipients with their unique immunological milieu are particularly susceptible to environmental exposures. Ambient particulate matter <2.5 μm (PM_2.5_) is associated with adverse outcomes after transplantation. Air pollution from wildfire smoke (WFS) is increasingly prevalent and may be more toxic than ambient air pollution from other sources. We aim to determine the association between WFS PM_2.5_ exposure and survival after heart transplantation.

**Methods:** Adult heart transplant recipients in the Organ Procurement and Transplantation Network (OPTN) registry (2009–2023) were linked to exposure to WFS PM_2.5_ and non-fire PM_2.5_ concentrations over 3-year windows at ZIP code level. Exposures were updated for recipients during follow-up and fixed before transplantation for donors. Time-varying Cox models included recipient and donor WFS and non-fire PM_2.5_ exposures simultaneously and were adjusted for recipient, donor, transplant, neighborhood, and climatic characteristics.

**Results:** A total of 38,110 transplant recipients were included in the study with a mean age of 53.4 yrs, men 73.6%, women 26.4%. At a median follow-up of 4.5 years, 9,484 patients (24.8%) had died. Compared with the lowest decile (≤0.15 μg/m^3^), recipient WFS PM_2.5_ exposure was associated with higher mortality, which was statistically significant in deciles 4 through 9 (hazard ratio [HR], 1.14–1.20). Mortality risk was not elevated in the highest decile. An estimated 962 deaths (10% of all the deaths) (95%CI, 332–1,558) were attributable to recipient exposure above the lowest decile. Recipient exposure to non-fire PM_2.5_ was not associated with increased mortality. Donor WFS PM_2.5_ exposure showed suggestive associations with recipient 30-day mortality (HR, 1.08–1.43 across deciles 2 through 10).

**Conclusions:** Long-term WFS PM_2.5_ was associated with higher mortality after heart transplantation, with roughly 1 in 10 deaths attributable to exposure. Findings for donor exposure suggest a potential association with early post-transplant mortality. As WFS contributes a rising proportion of ambient air pollution in the US, these findings support considering incorporation of mitigation strategies into routine post-transplant care and warrant further investigation of donor exposure as a potential risk factor for early post-transplant outcomes.

**Clinical Perspective:** *What Is New?:*

- In a national cohort of 38,110 heart transplant recipients between 2009 and 2023, long-term residential wildfire smoke PM_2.5_ exposure was associated with higher post-transplant mortality, whereas non-fire PM_2.5_ was not.
- Excess mortality risk was present at 3-year average wildfire smoke PM_2.5_ concentrations of 0.25–1.27 μg/m^3^, reflecting frequent light-to-moderate smoke day exposure rather than individual extreme smoke events.
- Pretransplant donor wildfire smoke PM_2.5_ exposure was associated with a trend towards higher 30-day mortality in transplant recipients.

*What Are the Clinical Implications?:*

- Wildfire smoke exposure at levels well below those that trigger air quality alerts is associated with increased mortality in heart transplant patients. Counseling on the risks of wildfire smoke exposure and appropriate mitigation strategies should be incorporated into routine post-transplant care
- The potential association between donor wildfire smoke exposure and early post-transplant mortality raises the possibility that environmental exposures before organ procurement may influence graft health, warranting further investigation.

## Introduction

In the US, wildfire smoke (WFS) has been increasing over the past decade and has partially offset decades of progress made by the Clean Air Act in improving ambient air quality.^1,2^ WFS plumes can also affect populations residing distantly from the origins of active fires.^1,2^ As its contribution to annual particulate air pollution increases, WFS has become an emerging challenge to improving cardiovascular health. Nationwide analyses have associated WFS PM_2.5_ exposure with cardiovascular mortality,^3–5^ incident heart failure,^6^ cardiovascular hospitalization,^7^ and stroke.^8^ Heart transplantation is the established treatment for patients with advanced heart failure. Advances in donor management, surgical techniques and immunosuppression have helped improve post-transplant survival. However, these gains have plateaued over the past two decades.^9^ While post-transplant care has largely centered on managing traditional risk factors, the impact of environmental exposures is only now gaining traction in organ transplantation.^10^ Furthermore, the specific impact of WFS on outcomes post-heart transplantation has not yet been investigated.

In addition to particulate matter, wildfire smoke is composed of nitric oxides, CO, and volatile organic compounds, with its composition largely dependent on the materials burned. Wildfire-derived PM_2.5_ differs from PM_2.5_ from other sources in its physicochemical composition, explaining the differences in toxicity.^11^ Evidence suggests greater cardiopulmonary risk associated with WFS PM_2.5_ than with equivalent concentrations of non-wildfire PM_2.5_.^12^

In this study, we linked national transplant registry data of adult heart transplant recipients and their donors in the US to residential estimates of WFS PM_2.5_ and non-fire PM_2.5_ concentrations. Our primary aim was to examine the association between recipients’ long-term WFS PM_2.5_ exposure and mortality after heart transplantation while accounting for non-fire PM_2.5_ exposures. As a secondary aim, we examined the association between pretransplant donor WFS PM_2.5_ exposure and recipient survival.

## Methods

### Study population

This study used data from the Organ Procurement and Transplantation Network (OPTN). The OPTN data system includes data on all donors, wait-listed candidates, and transplant recipients in the US, submitted by the members of the Organ Procurement and Transplantation Network (OPTN). The Health Resources and Services Administration (HRSA), U.S. Department of Health and Human Services, provides oversight of the activities of the OPTN contractor. We conducted a retrospective cohort study using the heart transplantation data and linked it to recipient and donor residential air pollution exposures. The analytic cohort comprised adult recipients who underwent primary heart-only transplantation between 2009 and 2023, a period determined by the availability of 3-year WFS PM_2.5_ exposure histories. Eligible recipients were required to have available residential information in the contiguous US and documented post-transplant follow-up. The date of heart transplantation was defined as cohort entry (time zero). Recipients were followed from the date of transplantation until death, the last recorded follow-up, or December 31, 2023, whichever occurred first. The administrative end of follow-up was determined by the availability of exposure histories used in the analysis. This study was deemed exempt from institutional review board approval by Yale University as it involved secondary analysis of de-identified data (IRB protocol ID: 2000040382).

### Exposure assessment

Wildfire smoke PM_2.5_ concentrations were obtained from a validated machine-learning model integrating satellite-derived smoke plume data, ground-based monitoring measurements, and meteorological variables, with 10-km estimates available at daily level across the contiguous US from 2006 through 2023.^13^ Residential exposures were assigned based on the residential ZIP Code Tabulation Area (ZCTA) of recipients and donors. For recipients, residential ZCTAs reported at transplantation were preferentially used, supplemented by waitlist registration records when transplant-time information was unavailable. The primary exposure metric was the mean WFS PM_2.5_ concentration over 3 years. Recipient exposure was treated as time-varying, beginning at transplantation and updated monthly throughout follow-up using a rolling 36-month window preceding each risk interval. Thus, exposure at transplantation reflected the preceding 3 years, whereas subsequent estimates progressively incorporated posttransplant exposure. In contrast, donor exposure was treated as a fixed baseline characteristic, calculated over the 3 years preceding transplantation and held constant throughout recipient follow-up. As a secondary exposure metric, we calculated the average annual number of days with WFS PM_2.5_ concentrations exceeding 5μg/m^3^ within the corresponding 3-year windows, annualized according to the number of days in each window. Total ambient PM_2.5_ concentrations were obtained from satellite-derived estimates of ground-level concentrations.^14^ Non-wildfire PM_2.5_ concentrations were calculated by subtracting WFS PM_2.5_ from total ambient PM_2.5_ and summarized using the same exposure windows and time-varying or fixed exposure definitions as the corresponding recipient and donor wildfire exposures.

### Outcomes

The primary outcome was all-cause mortality over the full follow-up. We also examined mortality within 30 days, administratively censoring follow-up at day 30. Causes of death were classified into 8 groups using OPTN cause-of-death codes, including cardiovascular, cerebrovascular, graft failure, infection, malignancy, pulmonary, multiple organ failure, and other or unknown. COVID-19 deaths were included in all-cause mortality but excluded from the infection-specific category.

### Covariates

Covariates were selected *a priori* and grouped by level. At the individual level, we included recipient age, sex, race, body mass index, OPTN status at transplant, serum creatinine, diabetes, and primary source of payment for the transplant, as well as pretransplant support, represented by temporary or durable mechanical circulatory support or mechanical ventilation. Donor and procedural factors included donor age, donor-to-recipient weight ratio, donor–recipient sex mismatch, and total ischemic time. At the health system level, we included transplant center volume. Since spatially patterned neighborhood conditions may influence both residential smoke exposure and post-transplant survival, we further adjusted for neighborhood socioeconomic deprivation, measured by the Area Deprivation Index,^15^ and for metropolitan residence, defined by Rural–Urban Commuting Area codes.^16^ To account for co-varying environmental conditions and secular trends, we included the annual mean temperature at the residential ZIP code tabulation area and calendar year.

### Statistical analysis

Baseline characteristics were summarized for recipient wildfire PM_2.5_ exposure at transplantation. We used time-varying Cox proportional hazards models, with time since transplantation as the underlying time scale, to estimate hazard ratios and 95% confidence intervals (CI) for mortality over full follow-up and within 30 days of transplantation. Models simultaneously included wildfire and non-wildfire PM_2.5_ exposures for recipients and donors, categorized into deciles with the lowest decile as the reference. For recipient exposures, cut-points were the deciles of the person-time distribution of the time-varying 3-year mean over the full follow-up, so that each decile contained 10% of person-time at risk. For donor exposures, cut-points were the deciles of the single pre-transplant value across donor–recipient pairs. All models were adjusted for the covariates described above, with annual mean temperature modeled using a natural cubic spline with three degrees of freedom. Robust standard errors were clustered by recipient. The proportional hazards assumption was assessed using scaled Schoenfeld residual tests and graphical diagnostics.

Sensitivity analyses examined sequential covariate adjustment, models including recipient or donor exposures separately, and wildfire smoke-day frequency as an alternative exposure metric. Recipient-only and donor-only models retained adjustment for the corresponding non-wildfire PM_2.5_ exposure. Non-wildfire PM_2.5_ concentration–response relationships were examined using natural cubic splines.

Subgroup analyses evaluated associations between recipient wildfire PM_2.5_ exposure and mortality over full follow-up by sex, age, race, transplant urgency, diabetes, smoking history, metropolitan residence, area deprivation, and total ischemic time. The full decile model was fitted within each subgroup using common full-cohort exposure cut points and the lowest decile as reference. Heterogeneity was assessed using joint Wald tests comparing the nine nonreference exposure coefficients between subgroups.

We examined cause-specific mortality using Cox models for cardiovascular disease, cerebrovascular disease, infection, malignancy, graft failure, pulmonary disease, multiple organ failure, and other or unknown causes. Each model included the same exposures and covariates as the all-cause mortality model, with deaths from competing causes censored at the time of death. We then estimated attributable deaths and population attributable fractions for recipient wildfire PM_2.5_ using adjusted decile-specific HRs and observed deaths, with the lowest exposure decile as the reference. Corresponding 95% CIs were obtained from 2,000 Monte Carlo simulations incorporating the covariance of the estimated coefficients.

Analyses were performed with R version 4.5.2 (R Foundation for Statistical Computing, Vienna, Austria) using the *survival* package. All tests were two-sided, and P values <0.05 were considered statistically significant. Subgroup and cause-specific analyses were considered exploratory given the number of comparisons performed.

## Results

The study included 38,110 adult heart transplant recipients (age at transplantation, 53.4±12.9 years), of whom 26.4% were women, 23.3% were Black, and 28.9% had diabetes (Table 1). During 197,810 person-years of follow-up, 9,484 recipients (24.9%) died, including 1,224 (3.2%) within 30 days of transplantation. Median observed follow-up was 4.47 years. Median 3-year wildfire PM_2.5_ concentrations were 0.38 μg/m^3^ (interquartile range, 0.22–0.68) for recipients and 0.34 μg/m^3^ (interquartile range, 0.21–0.60) for donors. Corresponding non-wildfire PM_2.5_ concentrations were 7.24 μg/m^3^ (interquartile range, 6.13–8.54) and 7.63 μg/m^3^ (interquartile range, 6.41–9.16), respectively (Table S1). Wildfire PM_2.5_ concentrations were highest in parts of the western US, whereas non-wildfire PM_2.5_ exhibited a different spatial distribution (Figure 1A&1B). Recipient and donor wildfire PM_2.5_ exposure increased markedly in the later years of the study period, while non-wildfire PM_2.5_ declined (Figure 1C&1D). Recipient and donor wildfire PM_2.5_ exposure were strongly correlated (Spearman ρ=0.78) (Figure S1). Because a 3-year mean reflects both how often and how heavily an area is affected by WFS, we examined the contribution of days at different smoke concentrations to the mean within each recipient exposure decile (Table S2). In deciles 2 through 7, days with wildfire PM_2.5_ concentrations of 15 μg/m^3^ or less accounted for 87% to 92% of the mean, and days above 35 μg/m^3^ accounted for 2% or less. In decile 10, days with concentrations above 35 μg/m^3^ accounted for 30% of the mean (Table S3).

**Figure 1.**
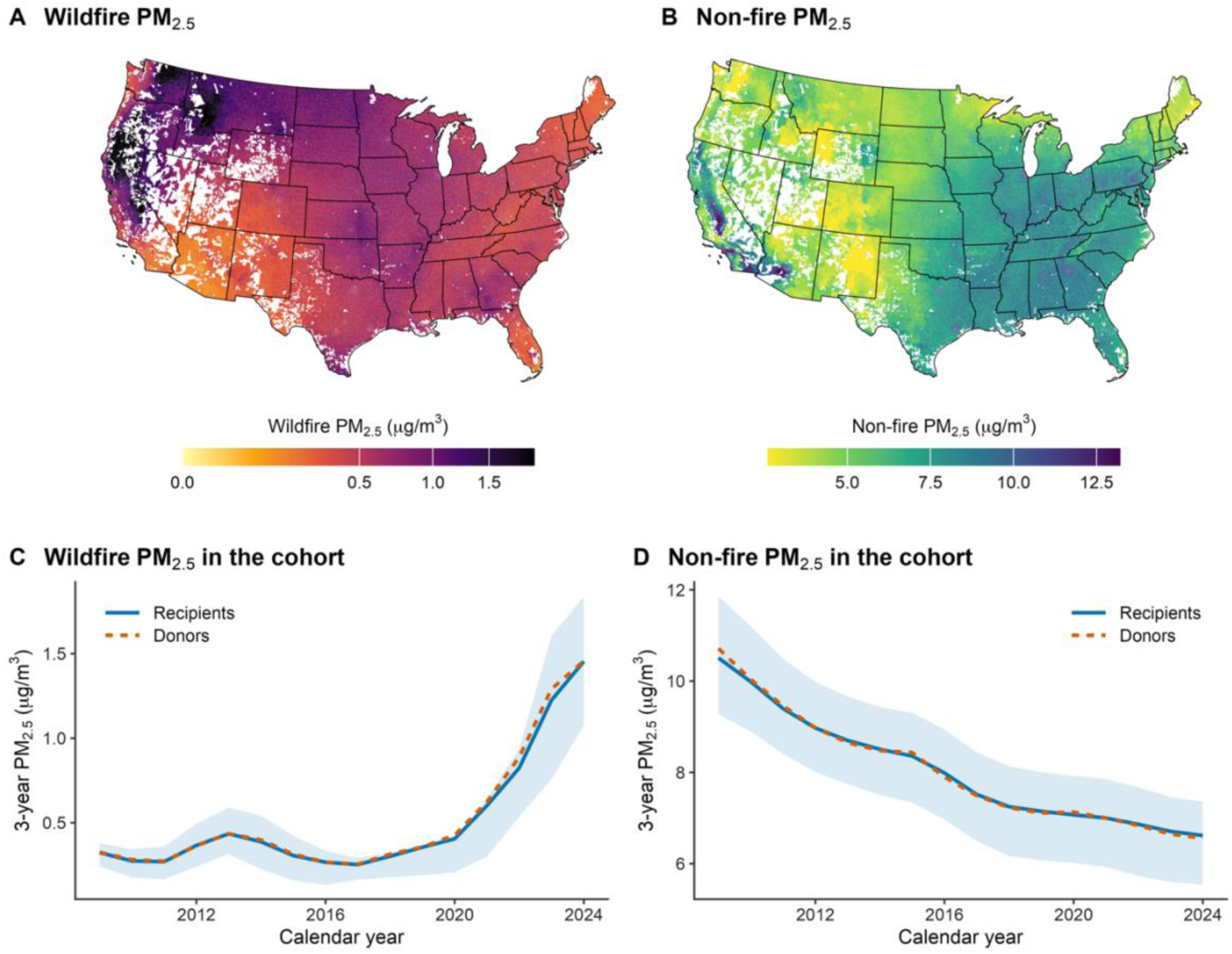
Spatial and temporal distributions of wildfire and non-fire PM_2.5_ exposure, 2006–2023. Mean 3-year wildfire smoke PM_2.5_ (A) and non-wildfire PM_2.5_ (B) by ZIP code tabulation area across the contiguous US, averaged across all 36-month windows from January 2006 through December 2023. White areas indicate locations not covered by ZCTAs. Annual mean 3-year wildfire (C) and non-fire (D) PM_2.5_ among recipients (person-time weighted; shaded band, interquartile range) and donors (mean at transplant) by calendar year. Non-fire PM_2.5_ is total PM_2.5_ minus wildfire smoke PM_2.5_.

**Table 1.** Baseline characteristics of adult heart transplant recipients.

| **Characteristic** | N = 38,110 |
|---|---|
| **Age, years** | 53.4 (12.9) |
| **Sex** |  |
| Male | 28,061 (73.6%) |
| Female | 10,049 (26.4%) |
| **Race** |  |
| Black | 8,879 (23.3%) |
| Non-black | 29,027 (76.2%) |
| Unknown | 204 (0.5%) |
| **Body-mass index, kg/m<sup>2</sup>** | 27.5 (5.0) |
| **OPTN status at transplant** |  |
| Status 1A/1-3 | 26,424 (69.3%) |
| Status 1B/4 | 10,050 (26.4%) |
| Status 2/6 | 1,636 (4.3%) |
| **Serum creatinine, mg/dL** | 1.19 (0.93, 1.50) |
| **Diabetes** |  |
| No | 27,073 (71.0%) |
| Yes | 11,009 (28.9%) |
| Unknown | 28 (0.1%) |
| **ECMO at transplant** | 1,177 (3.1%) |
| **IABP at transplant** | 5,809 (15.2%) |
| **Ventricular assist device at transplant** | 16,053 (42.1%) |
| **Mechanical ventilation at transplant** | 614 (1.6%) |
| **Inotropic support at transplant** | 14,694 (38.6%) |
| **Primary payer** |  |
| Private insurance | 18,119 (47.5%) |
| Public insurance | 19,785 (51.9%) |
| Other/Unknown | 206 (0.5%) |
| **Donor age, years** | 32.3 (10.8) |
| **Donor sex** |  |
| Male | 27,059 (71.0%) |
| Female | 11,051 (29.0%) |
| **Donor–recipient sex mismatch** | 8,658 (22.7%) |
| **Total ischemic time, hours** | 3.34 (1.16) |
| **Donor-to-recipient weight ratio** | 1.03 (0.25) |
| **Annual mean temperature, °C** | 14.8 (4.5) |
| **Area deprivation index** | 49.2 (27.3, 69.0) |
| **Residence (RUCA)** |  |
| Metropolitan | 32,094 (84.2%) |
| Non-metropolitan | 6,016 (15.8%) |
| **Death during follow-up** | 9,484 (24.9%) |

Data are presented as mean (SD), n (%), or Median (Q1, Q3). ECMO, extracorporeal membrane oxygenation; IABP, intra-aortic balloon pump; RUCA, rural-urban commuting area.

Recipient wildfire PM_2.5_ exposure was associated with mortality over the full follow-up period (Figure 2A and Table S4). In the fully adjusted joint model, hazard ratios (HRs) for mortality were elevated across deciles 4 through 9, ranging from 1.14 to 1.20 relative to the lowest decile (≤0.15 μg/m^3^). The HR in the highest decile (>1.27 μg/m^3^) was 1.00 (95% CI, 0.90–1.12), indicating no monotonic increase across exposure deciles. Using the lowest exposure decile as the reference, the estimated attributable burden was 962 deaths (95% CI, 332 to 1,558), representing 10.1% of all deaths (95% CI, 3.5% to 16.4%).

**Figure 2.**
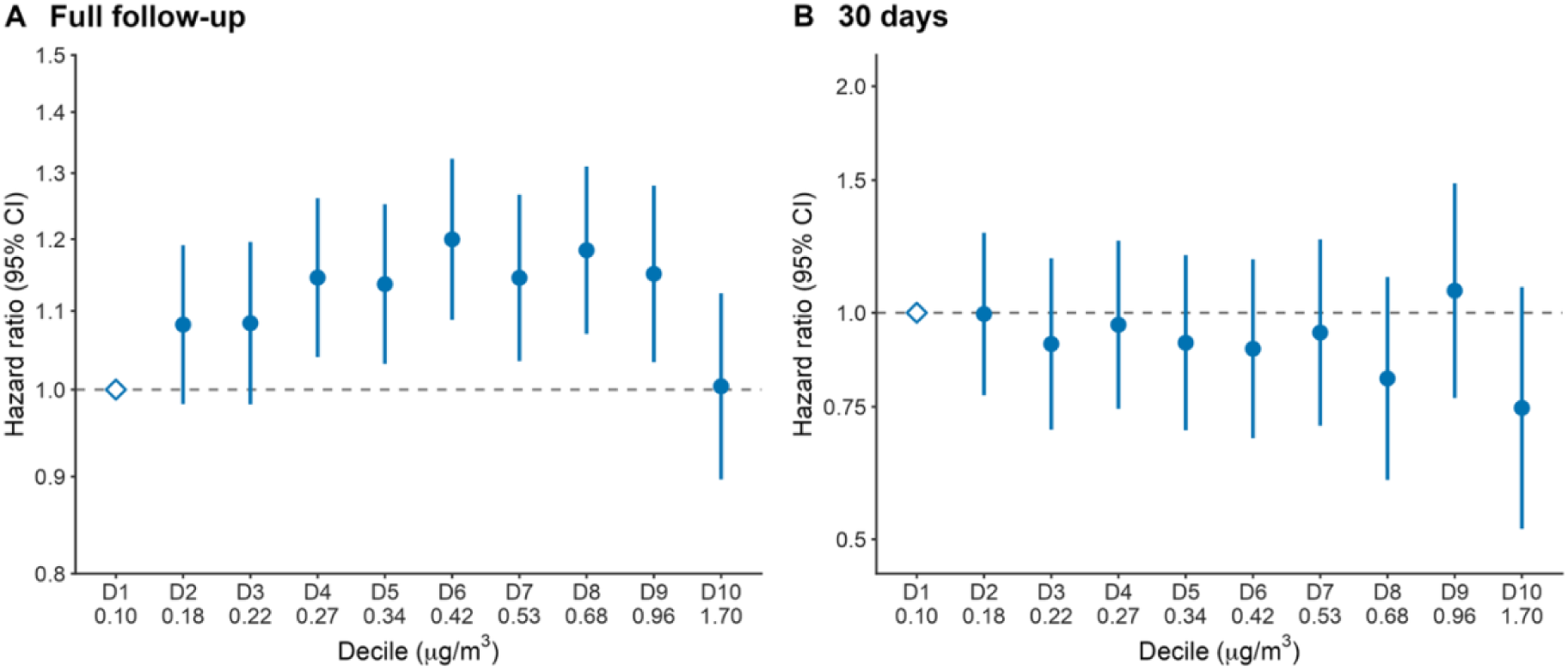
Recipient wildfire smoke exposure and mortality after heart transplantation. Hazard ratios (95% CIs) for all-cause mortality by decile of the recipient’s 3-year average wildfire smoke PM_2.5_ over full follow-up (A) and within 30 days of transplant (B). Estimates are from time-varying Cox models adjusted for recipient age, sex, race, body mass index, OPTN status, serum creatinine, diabetes, primary payer, area deprivation index, metropolitan residence, temporary mechanical support and ventricular assist device at transplant; total ischemic time, donor age, donor-to-recipient weight ratio and sex mismatch; transplant-center volume; annual mean temperature; and calendar year.

30-day post-transplant mortality was not affected by WFS exposure. HRs for recipient wildfire PM_2.5_ exposure were close to 1.0 across all nonreference deciles (Figure 2B). Analyses using the annual frequency of smoke days showed broadly similar patterns for recipient exposure (Figure S2 and Table S5). Recipient non-wildfire PM_2.5_ exposure showed no clear association with mortality at 30 days and over the entire follow-up period (Figure S3).

For donor wildfire PM_2.5_ exposure, HRs for 30-day mortality exceeded 1.0 in all nonreference deciles, although most 95% CIs included the null (Figure 3B and Table S4). CIs excluded 1.0 only in decile 3 (HR, 1.43; 95% CI, 1.09–1.88) and decile 8 (HR, 1.36; 95% CI, 1.01–1.84). Estimates over the full follow-up period were closer to 1.0, ranging from 0.95 to 1.11 (Figure 3A). Analyses using donor smoke-day frequency showed a similar pattern for 30-day mortality (Figure S2 and Table S5).

**Figure 3.**
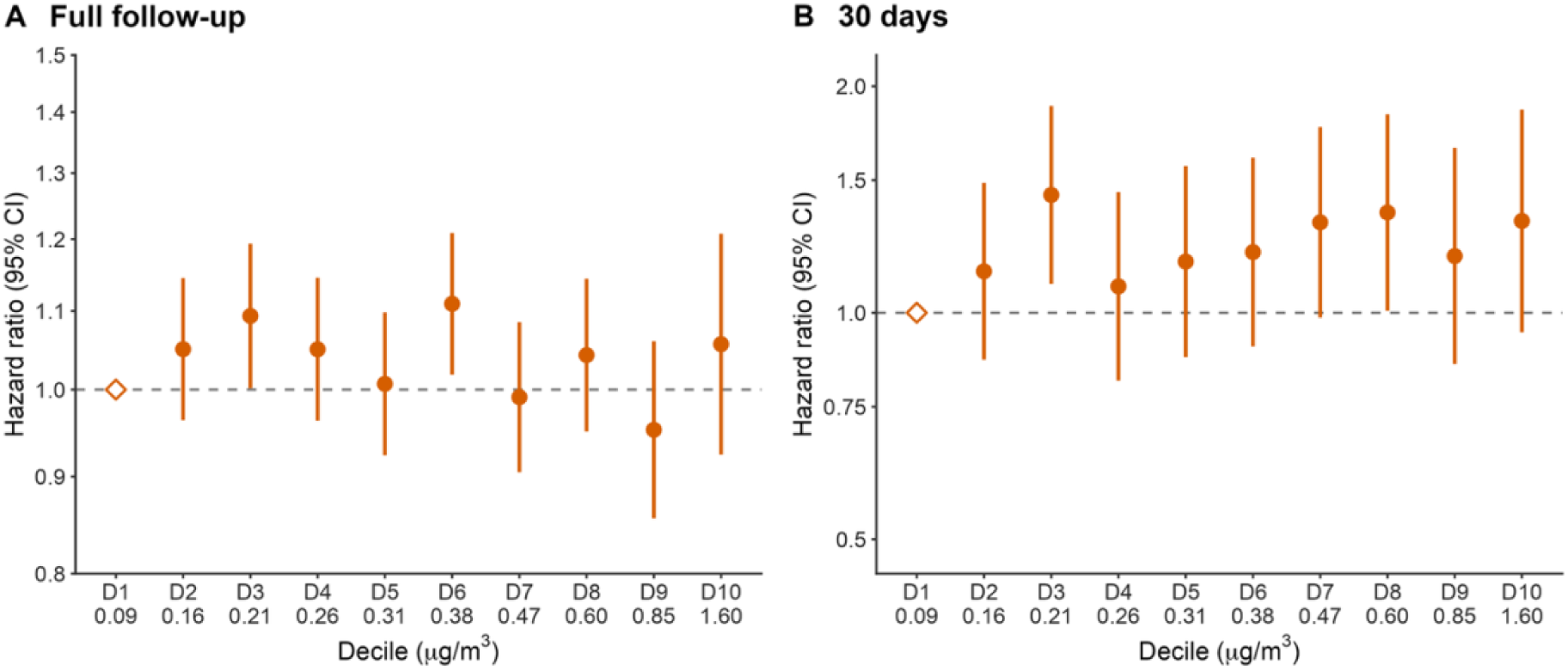
Donor wildfire smoke exposure before transplant and posttransplant mortality. Hazard ratios (95% CIs) for all-cause mortality by decile of the donor’s 3-year average wildfire smoke PM_2.5_ before transplant, over full follow-up (A) and within 30 days of transplant (B). Estimates are from time-varying Cox models adjusted for recipient age, sex, race, body mass index, OPTN status, serum creatinine, diabetes, primary payer, area deprivation index, metropolitan residence, temporary mechanical support and ventricular assist device at transplant; total ischemic time, donor age, donor-to-recipient weight ratio and sex mismatch; transplant-center volume; annual mean temperature; and calendar year.

No evidence of nonproportionality was detected for recipient or donor wildfire PM_2.5_ exposure (P = 0.929 and P = 0.270, respectively). Wildfire PM_2.5_ estimates were broadly similar in joint and recipient-only or donor-only models (Figure S5), and the principal patterns persisted across sequential covariate adjustment (Figure S6).

In exploratory subgroup analyses, HR point estimates were generally higher among women and recipients aged ≥65 years, and among Black recipients across several intermediate exposure deciles (Figure 4). Joint interaction tests did not provide evidence of differences by sex, age, or race. Differences in the pattern of association were suggested by diabetes status (P=0.03) and neighborhood deprivation (P=0.02), although neither factor showed consistently higher HRs in one subgroup across exposure deciles. The remaining interaction tests were not significant (Figure S7).

**Figure 4.**
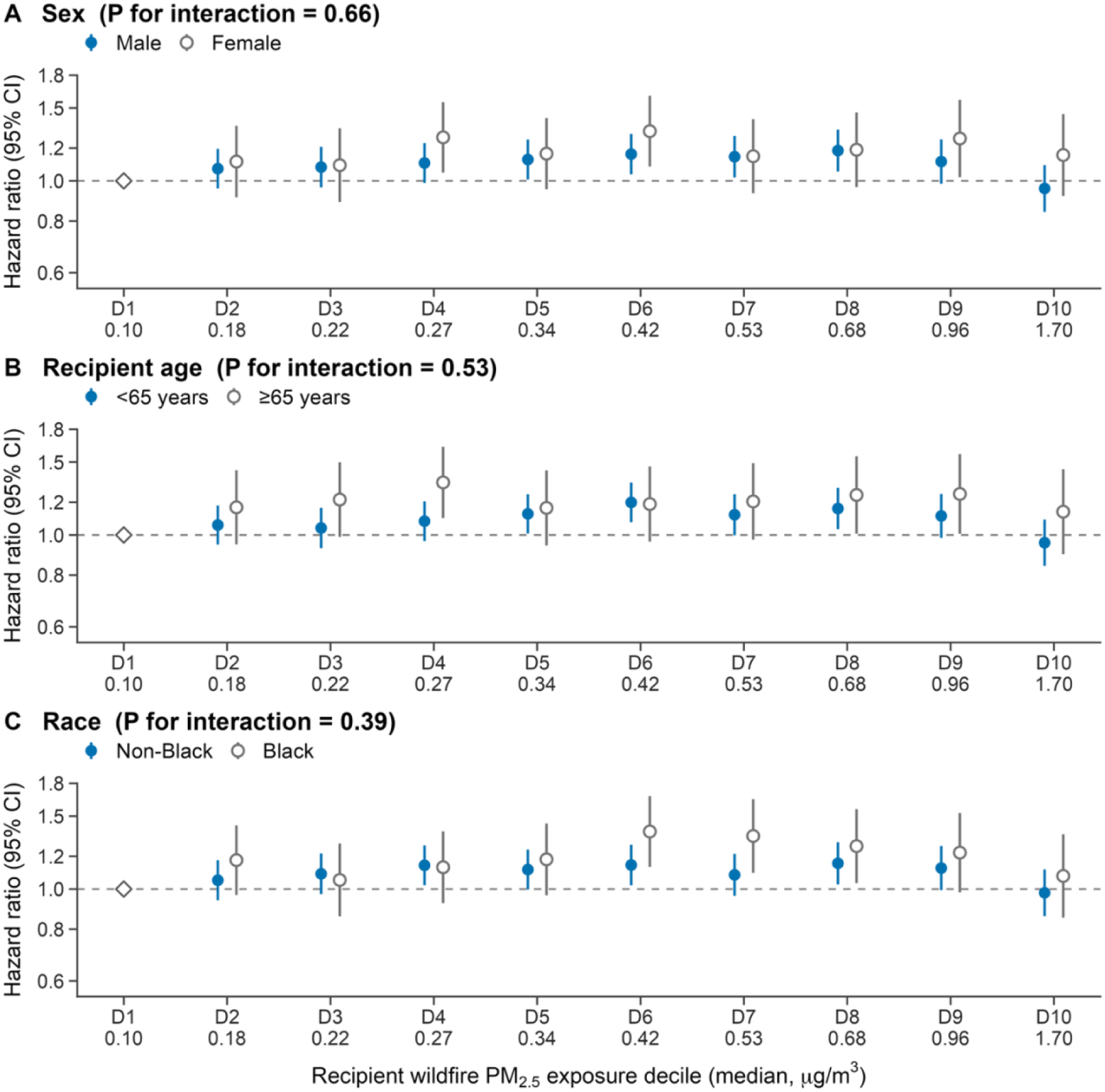
Subgroup analysis of recipient wildfire PM_2.5_ decile 6 (0.38–0.48 µg/m^3^) versus decile 1 (≤0.15 µg/m^3^) and long-term mortality.

Cardiovascular disease and infection were the most common specified causes of death, accounting for 15.8% and 13.2% of deaths, respectively. No clear associations were observed with individual specified causes of death (Table 2). The HR for the combined category of other or unknown causes, which accounted for 27.8% of deaths, was 1.31 (95% CI, 1.09 to 1.58). Estimates across all exposure deciles are shown in Figure S4.

**Table 2.** Cause-specific mortality comparing the sixth with the lowest decile of recipient wildfire PM_2.5_ exposure.

| **Cause of death** | **Deaths, n (%)** | **HR (95%CI)** |
|---|---|---|
| All causes | 9,484 (100.0) | 1.20 (1.09–1.32) |
| Cardiovascular | 1,501 (15.8) | 1.10 (0.87–1.40) |
| Infection | 1,250 (13.2) | 1.11 (0.84–1.46) |
| Malignancy | 897 (9.5) | 0.92 (0.67–1.28) |
| Graft failure | 891 (9.4) | 1.18 (0.87–1.59) |
| Multiple organ failure | 776 (8.2) | 0.89 (0.63–1.27) |
| Pulmonary | 637 (6.7) | 1.23 (0.82–1.85) |
| Cerebrovascular | 475 (5.0) | 1.27 (0.82–1.97) |
| Other or unknown | 2,640 (27.8) | 1.31 (1.09–1.58) |

## Discussion

In this national cohort of 38,110 adult heart transplant recipients, wildfire PM_2.5_ exposure was associated with posttransplant mortality after accounting for non-fire PM_2.5_ and clinical, transplant, and neighborhood characteristics. Recipient wildfire PM_2.5_ exposure was associated with mortality over the duration of follow-up, with elevated hazard risk across several intermediate and higher exposure deciles. Donor wildfire PM_2.5_ exposure was associated with higher recipient 30-day mortality, with HRs exceeding 1.0 across all nonreference deciles, although only two reached statistical significance. Analyses of smoke-day frequency yielded similar patterns. These findings extend the understanding of the impact of environmental influences on heart transplant survival to include WFS, and raise the possibility that donor environmental exposures may also be relevant to early post-transplant outcomes.

Our findings identify long-term WFS PM_2.5_ exposure as a potentially modifiable determinant of post-transplant survival among heart transplant recipients, and, to our knowledge, provide the first evidence on this rapidly growing environmental threat in any solid organ transplant population. The finding is consistent with, and extends, a convergent body of evidence regarding the health toll that WFS exacts on the health of US populations. Among adults aged ≥60 years in Southern California, those at the 95th versus the 5th percentile of 3-year mean WFS PM_2.5_ exposure had 7% higher odds of death.^4^ In patients with lung cancer, each 1 µg/m^3^ increase in 3-year mean wildfire PM_2.5_ concentration was associated with a 7.8% higher risk of death.^17^ Estimated over the same 3-year window, the hazard ratios of 1.14 to 1.20 observed in this study across the middle and upper deciles of exposure suggest that heart transplant recipients may be considerably more susceptible, although the exposure contrasts are not directly equivalent.

The pathophysiological mechanisms by which air pollution affects the cardiovascular system are well established.^18^ The biological pathways linking WFS to cardiovascular outcomes remain less well characterized, but they may overlap with those of general air pollution. Inhaled wildfire PM_2.5_ can cause activation of the hypothalamic-pituitary-adrenal axes by direct absorption from the nasal mucosa and cause autonomic dysfunction. WFS PM_2.5_ deposited in the alveoli can cause local and systemic inflammation with oxidative stress and resultant endothelial dysfunction and thrombosis. Ultrafine PM can cross the alveolar barrier and enter the bloodstream and deposit in the cardiac endothelium, causing local inflammation and promoting atherosclerosis.^19^ Exposure to wood smoke causes increased arterial stiffness and heart rate and a reduction in heart rate variability, increasing susceptibility to arrhythmias.^20^ Long-term immunosuppression with chronic steroids, calcineurin inhibitors, and mTOR inhibitors causes increased risk of hypertension, diabetes, dyslipidemia and renal dysfunction.^21^ The allograft itself is susceptible to cardiac allograft vasculopathy, an immune-mediated form of accelerated atherosclerosis, and the systemic inflammation, oxidative stress, and endothelial dysfunction induced by particulate matter could plausibly accelerate it.^22^ Lifelong immunosuppression may alter immune and inflammatory responses to smoke PM_2.5_, potentially influencing susceptibility to its adverse health effects.^23^ WFS exposure may exacerbate these conditions through shared inflammatory and vascular pathways.^19,24^

Of particular interest, we show increased mortality only with wildfire PM_2.5_ exposure. Non-wildfire PM_2.5_ showed no clear association with mortality across its exposure range. Whereas a prior study examined total PM_2.5_ and post-transplant outcomes among recipients transplanted between 2004 and 2015,^10^ our study distinguished associations with wildfire and non-fire PM_2.5_ during a more recent period characterized by increasing wildfires. Wildfire PM_2.5_ has been associated with incident heart failure among Medicare beneficiaries^7^. At equivalent concentrations, WFS showed increased mortality among older adults with lung cancer compared to non-WFS exposure.^17^ WFS particles have shown greater oxidative potential and pulmonary toxicity than non-fire particles per unit mass.^19,25^ Wildfire PM_2.5_ is dominated by submicron particles, which deposit more efficiently in the alveolar region,^19,26^ and is rich in hazardous organic carbon, black carbon, and polycyclic aromatic hydrocarbons.^19,25^ Organic carbon was also among the PM_2.5_ constituents most strongly associated with graft failure and death after kidney transplantation,^27^ suggesting that the components characteristic of smoke may be particularly relevant to transplant recipients.

Excess mortality risk in our analysis was evident well below the highest exposure concentrations, at long-term wildfire PM_2.5_ averages of 0.25 to 1.27 µg/m^3^. These exposures may appear small but reflect intermittent episodes of smoke exposure over a period of 3 years. For instance, in decile 6, recipients had about 33 days per year of light WFS (≤5 µg/m^3^) and 10 days of moderate smoke (5–15 µg/m^3^) concentration, which together accounted for nearly 88% of their average exposure, whereas days with concentrations above 35 µg/m^3^ were almost absent (2%). Deciles 2 through 7 had a similar composition and the excess risk therefore reflected frequent light-to-moderate WFS rather than extreme smoke events. Associations at comparably low long-term concentrations have been reported in the general US population,^3^ and among 65 million Medicare beneficiaries, the risk of cardiovascular hospitalization peaked at moderate 3-year wildfire PM_2.5_ concentrations of 0.26 to 0.32 µg/m^3^.^7^ Of note, in our study, the cohort in the highest decile, which did not show an increased risk of mortality, had a different exposure profile. Days with concentrations above 35 µg/m^3^ accounted for 30% of their average exposure, compared with 2% or less in deciles 1 through 7. This counterintuitive finding may be explained by severe smoke events often prompting protective behaviors (either due to visible smoke or local public health alerts) which may have lowered the personal exposure of study subjects in the highest PM_2.5_ decile,^28^ whereas more frequent, lower-intensity smoke exposures may have gone unnoticed and unmitigated.

The consistently elevated HRs for 30-day mortality across donor wildfire PM_2.5_ exposure deciles raise the possibility that the consequences of environmental exposures experienced by donors may extend to transplant recipients. One potential explanation involves subclinical myocardial injury that may become clinically relevant during the peri-operative period when the graft is particularly vulnerable to ischemia–reperfusion injury. Experimental studies have shown that PM_2.5_ exposure can induce myocardial mitochondrial dysfunction and aggravated ischemia–reperfusion injury,^29^ and long-term PM_2.5_ exposure has been associated with diffuse myocardial fibrosis.^30^ Further studies incorporating direct measures of donor myocardial injury and graft function are needed to determine whether these mechanisms contribute to early post-transplant mortality.

These findings have practical implications for post-transplant care. An estimated 1 in 10 deaths in our cohort was attributable to recipient WFS PM_2.5_ exposure above the lowest decile, and unlike many determinants of survival after transplantation, this exposure can be mitigated. With median post-heart transplant survival now exceeding a decade, recipients accumulate this exposure over many wildfire seasons. There may thus be a role for personal risk mitigation interventions. Because much of the excess mortality risk from smoke exposure in our cohort arose from light-to-moderate smoke days that seldom trigger air quality alerts, protective advice that depends on alerts alone is unlikely to be sufficient. Incorporating risks of WFS exposure into routine post-transplant education and counseling, with attention to recipients living in areas with frequent wildland and forest fires, may be a practical first step. Future studies should measure personal exposures in transplant recipients and test whether air filtration and other mitigation strategies improve post-transplant outcomes.

Our study has several notable strengths. We sampled from a registry that captures all heart transplants performed in the US, thus the cohort was not restricted by selection bias. Recorded deaths were also ascertained through center reporting supplemented by national death records. Exposure was assessed with daily, source-specific estimates and updated monthly, which allowed WFS to be distinguished from other PM_2.5_ sources and captured changes in exposure over many years of follow-up.

Our study also has several limitations. First, WFS PM_2.5_ was estimated by a prediction model, and errors may be larger at the low concentrations that separated most deciles. Decile assignment, however, depended on the relative ranking of long-term exposure, and associations were consistent when exposure was expressed as smoke days. Such errors are also unlikely to be related to post-transplant mortality. Second, our estimates reflect ambient concentrations at the residential level, the measure on which air quality standards and public advisories are based, rather than personal exposures at the individual level. The associations therefore describe the risk of living in smoke-affected areas and do not account for residential moves, time spent elsewhere, indoor infiltration, or protective behaviors, which together determine individual air pollution exposure. Third, causes of death are reported by transplant centers without central adjudication and 15.4% were unknown and missing. No alternative national source of cause of death exists for transplant recipients, and the same fields underlie transplant outcome monitoring in the United States; our primary outcome, all-cause mortality, is ascertained through mandatory reporting supplemented by national death records and is unaffected. Finally, our findings are limited to the United States, and their applicability to countries with different wildland smoke patterns and ambient air pollution from variable sources remains to be established.

## Conclusions

In US heart transplant recipients, long-term exposure to WFS PM_2.5_ was associated with higher mortality. Our findings also provide suggestive evidence linking pretransplant donor WFS exposure to early post-transplant mortality. As WFS contributes a growing share of air pollution in the US, these findings support incorporating assessment of smoke exposure into routine post-transplant care and warrant further studies to identify optimal mitigation strategies.

## Disclaimer

The data reported here have been supplied by UNOS as the contractor for the Organ Procurement and Transplantation Network (OPTN). The interpretation and reporting of these data are the responsibility of the author(s) and in no way should be seen as an official policy of or interpretation by the OPTN or the U.S. Government.

## Data Availability

The data reported here have been supplied by UNOS as the contractor for the Organ Procurement and Transplantation Network (OPTN), thus are not publicly available.

