## Supplemental material for "Long-Term Wildfire Smoke Exposure and Survival After Heart Transplantation"

**Table S1. Distribution of 3-year wildfire and non-fire $PM_{2.5}$ exposures**

| Exposure | Mean (SD) | Median (Q1, Q3) | P5 | P10 | P90 | P95 | P99 | Max |
|---|---|---|---|---|---|---|---|---|
| **Recipient** | | | | | | | | |
| Wildfire $PM_{2.5}$ ($μg/m^3$) | 0.56 (0.54) | 0.38 (0.22, 0.68) | 0.10 | 0.15 | 1.27 | 1.70 | 2.61 | 10.36 |
| Non-fire $PM_{2.5}$ ($μg/m^3$) | 7.43 (2.01) | 7.24 (6.13, 8.54) | 4.43 | 5.11 | 9.97 | 11.28 | 13.12 | 19.68 |
| No. days≥5 $μg/m^3$ | 12.6 (10.4) | 9.3 (5.3, 16.3) | 2.0 | 3.0 | 27.0 | 35.7 | 48.4 | 78.1 |
| **Donor** | | | | | | | | |
| Wildfire $PM_{2.5}$ ($μg/m^3$) | 0.51 (0.52) | 0.34 (0.21, 0.60) | 0.09 | 0.13 | 1.09 | 1.60 | 2.61 | 10.89 |
| Non-fire $PM_{2.5}$ ($μg/m^3$) | 7.86 (2.21) | 7.63 (6.41, 9.16) | 4.46 | 5.26 | 10.81 | 11.93 | 13.69 | 19.90 |
| No. days≥5 $μg/m^3$ | 11.8 (9.9) | 8.7 (5.3, 15.0) | 1.7 | 2.7 | 24.7 | 33.0 | 47.4 | 78.1 |

**Table S2. Decile cut-points of the 3-year exposures used in the models**

| Decile | Recipient | | | Donor | | |
|---|---|---|---|---|---|---|
| | **Wildfire $PM_{2.5}$[1]** | **Non-fire $PM_{2.5}$[1]** | **No. of days $\geq 5$ $\mu g/m^3$** | **Wildfire $PM_{2.5}$[1]** | **Non-fire $PM_{2.5}$[1]** | **No. of days $\geq 5$ $\mu g/m^3$** |
| D1 | 0.01–0.15 | 0.38–5.11 | 0.0–3.0 | 0.01–0.13 | 0.87–5.26 | 0.0–2.7 |
| D2 | 0.15–0.20 | 5.11–5.86 | 3.3–4.7 | 0.13–0.19 | 5.26–6.11 | 3.0–4.7 |
| D3 | 0.20–0.25 | 5.86–6.38 | 5.0–6.0 | 0.19–0.23 | 6.11–6.67 | 4.7–5.7 |
| D4 | 0.25–0.30 | 6.38–6.82 | 6.0–7.3 | 0.23–0.28 | 6.67–7.16 | 6.0–7.0 |
| D5 | 0.30–0.38 | 6.82–7.24 | 7.7–9.3 | 0.28–0.34 | 7.16–7.63 | 7.3–8.7 |
| D6 | 0.38–0.48 | 7.24–7.68 | 9.7–12.0 | 0.34–0.42 | 7.63–8.19 | 8.7–11.0 |
| D7 | 0.48–0.60 | 7.68–8.23 | 12.0–14.3 | 0.42–0.53 | 8.19–8.81 | 11.0–13.7 |
| D8 | 0.60–0.79 | 8.23–8.89 | 14.7–18.7 | 0.53–0.69 | 8.81–9.56 | 13.7–17.3 |
| D9 | 0.79–1.27 | 8.89–9.97 | 18.7–27.0 | 0.69–1.09 | 9.56–10.81 | 17.3–24.7 |
| D10 | 1.27–10.36 | 9.97–19.68 | 27.0–78.1 | 1.09–10.89 | 10.81–19.90 | 24.7–78.1 |

[1]Unit: $\mu g/m^3$

**Table S3. Contribution of days at different wildfire $PM_{2.5}$ concentrations to the 3-year mean recipient wildfire $PM_{2.5}$**

| | | | Daily wildfire $PM_{2.5}$, $\mu g/m^3$ | | | | | | | |
|---|---|---|---|---|---|---|---|---|---|---|
| | | | **Contribution to the mean by daily concentration, $\mu g/m^3$ (%)** | | | | **Days per year by daily concentration** | | | |
| **Decile** | **Range, $\mu g/m^3$** | **Mean, $\mu g/m^3$** | **0-5** | **5-15** | **15-35** | **>35** | **0-5** | **5-15** | **15-35** | **>35** |
| D1 | 0.01–0.15 | 0.10 | 0.05 (54) | 0.04 (41) | 0.00 (4) | 0.00 (0) | 12.2 | 2.0 | <0.1 | <0.1 |
| D2 | 0.15–0.20 | 0.18 | 0.08 (44) | 0.08 (48) | 0.01 (8) | 0.00 (1) | 17.3 | 4.0 | 0.3 | <0.1 |
| D3 | 0.20–0.25 | 0.22 | 0.09 (39) | 0.11 (51) | 0.02 (9) | 0.00 (1) | 19.4 | 5.2 | 0.4 | <0.1 |
| D4 | 0.25–0.30 | 0.27 | 0.10 (38) | 0.14 (50) | 0.03 (10) | 0.00 (1) | 21.8 | 6.2 | 0.5 | <0.1 |
| D5 | 0.30–0.38 | 0.34 | 0.13 (39) | 0.17 (51) | 0.03 (9) | 0.00 (1) | 27.6 | 7.9 | 0.6 | <0.1 |
| D6 | 0.38–0.48 | 0.43 | 0.16 (37) | 0.22 (51) | 0.04 (10) | 0.01 (2) | 32.8 | 10.0 | 0.8 | <0.1 |
| D7 | 0.48–0.60 | 0.53 | 0.20 (37) | 0.27 (50) | 0.06 (11) | 0.01 (2) | 40.4 | 12.3 | 1.0 | <0.1 |
| D8 | 0.60–0.79 | 0.68 | 0.23 (34) | 0.33 (48) | 0.09 (13) | 0.03 (5) | 45.3 | 14.9 | 1.6 | 0.3 |
| D9 | 0.79–1.27 | 0.98 | 0.31 (31) | 0.43 (43) | 0.15 (15) | 0.10 (10) | 58.5 | 19.6 | 2.6 | 0.6 |
| D10 | 1.27–10.36 | 1.87 | 0.37 (20) | 0.61 (33) | 0.32 (17) | 0.57 (30) | 68.3 | 27.2 | 5.4 | 2.5 |

**Table S4. Hazard ratios for post-transplant mortality by decile of wildfire $PM_{2.5}$ of recipients and donors**

| Exposure | Decile | Full follow-up | 30 days |
| --- | --- | --- | --- |
| Recipient wildfire $PM_{2.5}$ | D1 | 1.00 (reference) | 1.00 (reference) |
| | D2 | 1.08 (0.98–1.19) | 1.00 (0.78–1.28) |
| | D3 | 1.08 (0.98–1.20) | 0.91 (0.70–1.18) |
| | D4 | 1.15 (1.04–1.26) | 0.96 (0.75–1.25) |
| | D5 | 1.14 (1.03–1.25) | 0.91 (0.70–1.19) |
| | D6 | 1.20 (1.09–1.32) | 0.90 (0.68–1.18) |
| | D7 | 1.15 (1.04–1.27) | 0.94 (0.71–1.25) |
| | D8 | 1.18 (1.07–1.31) | 0.82 (0.60–1.12) |
| | D9 | 1.15 (1.03–1.28) | 1.07 (0.77–1.49) |
| | D10 | 1.00 (0.90–1.12) | 0.75 (0.52–1.08) |
| Donor wildfire $PM_{2.5}$ | D1 | 1.00 (reference) | 1.00 (reference) |
| | D2 | 1.05 (0.96–1.14) | 1.14 (0.87–1.49) |
| | D3 | 1.09 (1.00–1.19) | 1.43 (1.09–1.88) |
| | D4 | 1.05 (0.96–1.15) | 1.08 (0.81–1.45) |
| | D5 | 1.01 (0.92–1.10) | 1.17 (0.87–1.57) |
| | D6 | 1.11 (1.02–1.21) | 1.20 (0.90–1.61) |
| | D7 | 0.99 (0.90–1.09) | 1.32 (0.99–1.76) |
| | D8 | 1.04 (0.95–1.14) | 1.36 (1.01–1.84) |
| | D9 | 0.95 (0.86–1.06) | 1.19 (0.85–1.66) |
| | D10 | 1.06 (0.92–1.21) | 1.32 (0.94–1.86) |

**Table S5. Hazard ratios for post-transplant mortality by decile of annual number of smoke days ≥5 μg/$m^3$of recipients and donors**

| Exposure | Decile | Full follow-up | 30 days |
| --- | --- | --- | --- |
| Recipient smoke days≥5 μg/$m^3$ | D1 | 1.00 (reference) | 1.00 (reference) |
| | D2 | 1.13 (1.03–1.24) | 1.12 (0.88–1.43) |
| | D3 | 1.09 (0.99–1.20) | 1.03 (0.79–1.33) |
| | D4 | 1.09 (0.99–1.20) | 0.90 (0.70–1.18) |
| | D5 | 1.10 (1.00–1.21) | 0.95 (0.73–1.24) |
| | D6 | 1.19 (1.08–1.31) | 0.96 (0.73–1.25) |
| | D7 | 1.18 (1.07–1.30) | 1.01 (0.76–1.33) |
| | D8 | 1.15 (1.04–1.27) | 1.01 (0.75–1.35) |
| | D9 | 1.11 (1.00–1.23) | 0.96 (0.70–1.31) |
| | D10 | 1.08 (0.97–1.20) | 1.02 (0.72–1.44) |
| Donor smoke days≥5 μg/$m^3$ | D1 | 1.00 (reference) | 1.00 (reference) |
| | D2 | 1.11 (1.02–1.21) | 1.24 (0.96–1.61) |
| | D3 | 1.08 (0.98–1.18) | 1.44 (1.09–1.89) |
| | D4 | 1.10 (1.01–1.20) | 1.21 (0.92–1.59) |
| | D5 | 1.05 (0.96–1.14) | 1.23 (0.93–1.63) |
| | D6 | 1.04 (0.95–1.13) | 1.01 (0.75–1.35) |
| | D7 | 1.15 (1.05–1.25) | 1.51 (1.15–1.99) |
| | D8 | 1.02 (0.92–1.11) | 1.32 (0.99–1.76) |
| | D9 | 1.01 (0.91–1.12) | 1.26 (0.92–1.72) |
| | D10 | 1.08 (0.95–1.24) | 1.25 (0.90–1.73) |

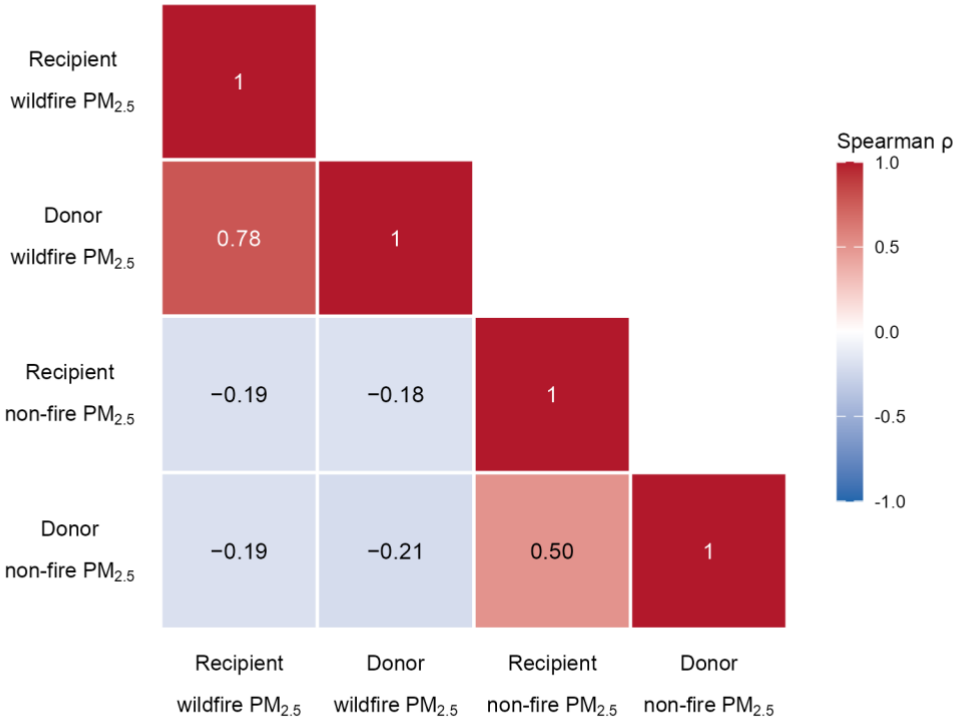


**Figure S1. Correlations among recipient and donor wildfire and non-fire $PM_{2.5}$ exposures**

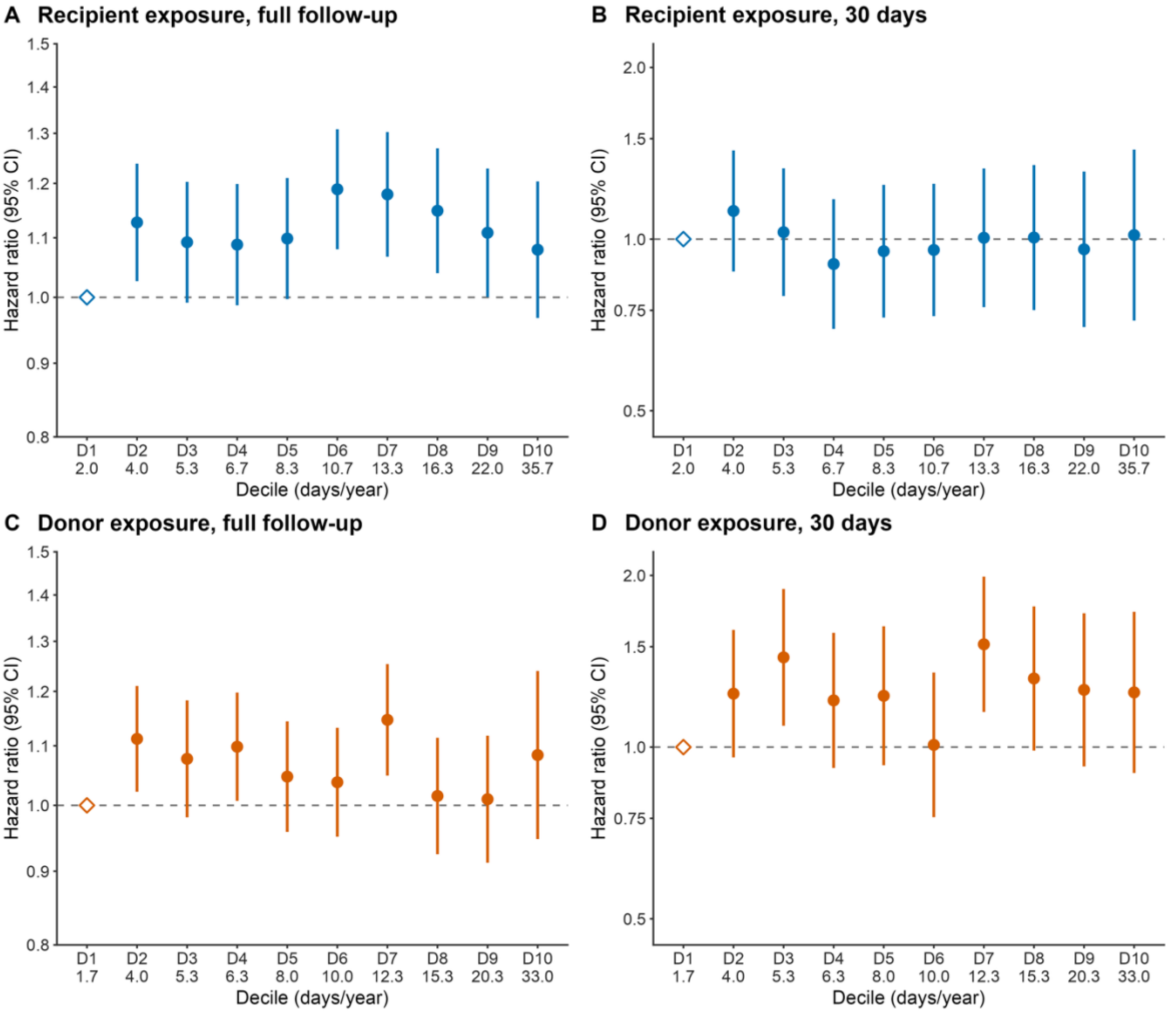


**Figure S2. Annual number of smoke days and mortality after heart transplantation.**

Hazard ratios (95% CIs) by decile of the 3-year average annual number of days with wildfire smoke PM2.5 >5 $\mu g/m^3$, for recipient (A, B) and donor (C, D) exposure, over full follow-up (A, C) and within 30 days of transplant (B, D).

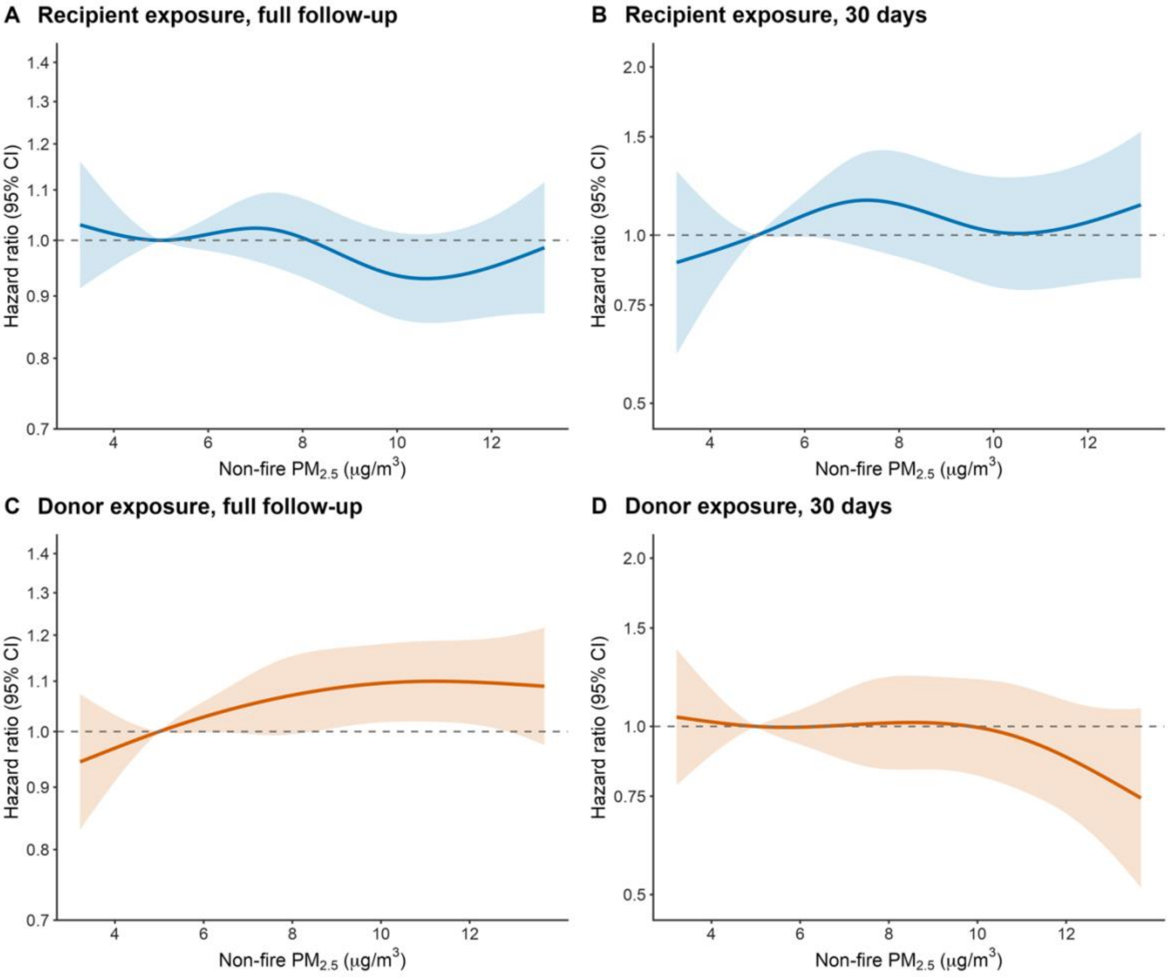


**Figure S3. Exposure–response relationships between non-fire $PM_{2.5}$ and mortality after heart transplantation.**

Hazard ratios and 95% CIs for recipient (A, B) and donor (C, D) 3-year non-fire $PM_{2.5}$, over full follow-up (A, C) and within 30 days of transplant (B, D), relative to 5 $\mu g/m^3$.

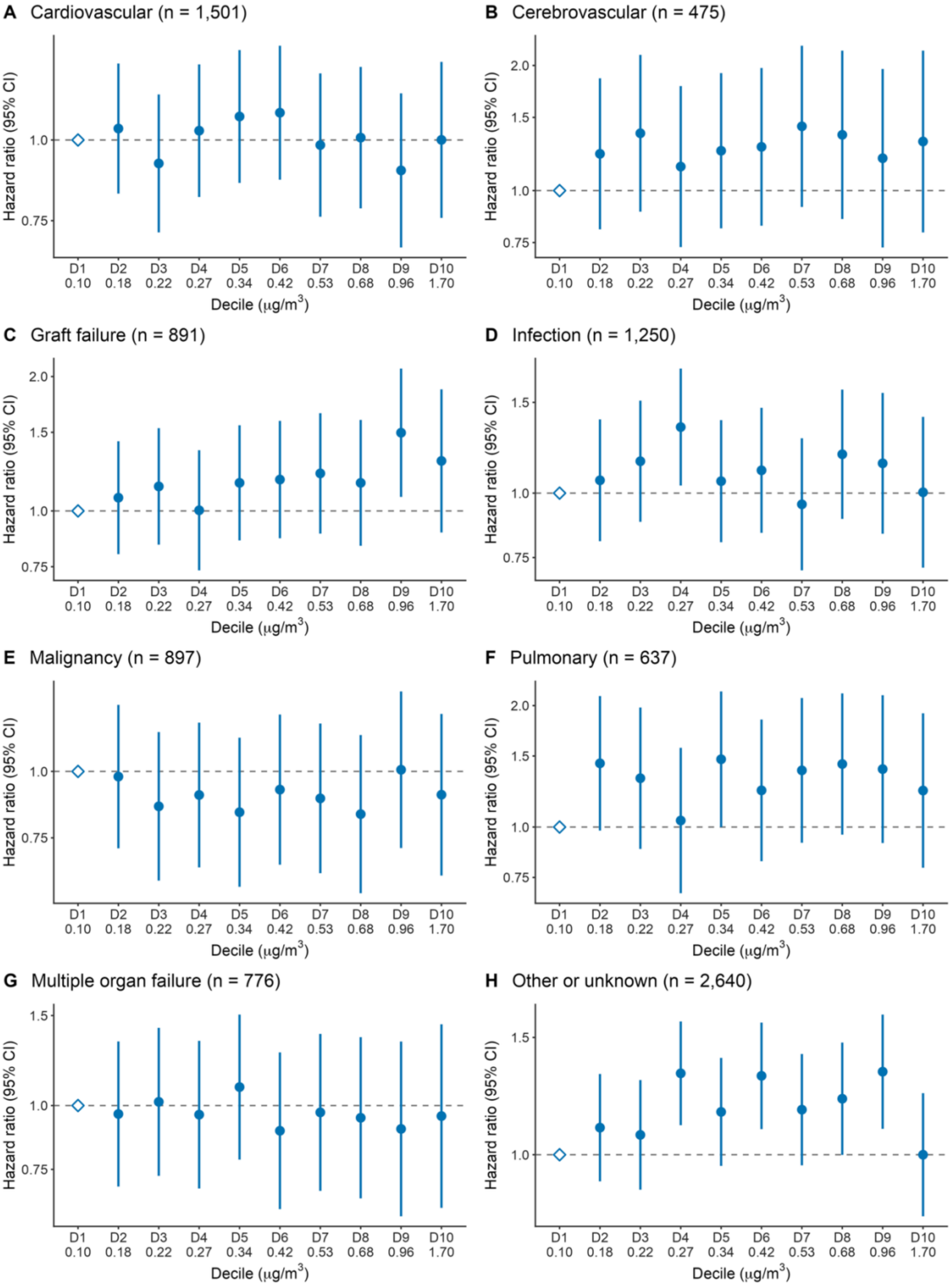


**Figure S4. Recipient wildfire $PM_{2.5}$ and cause-specific mortality after heart transplant.**

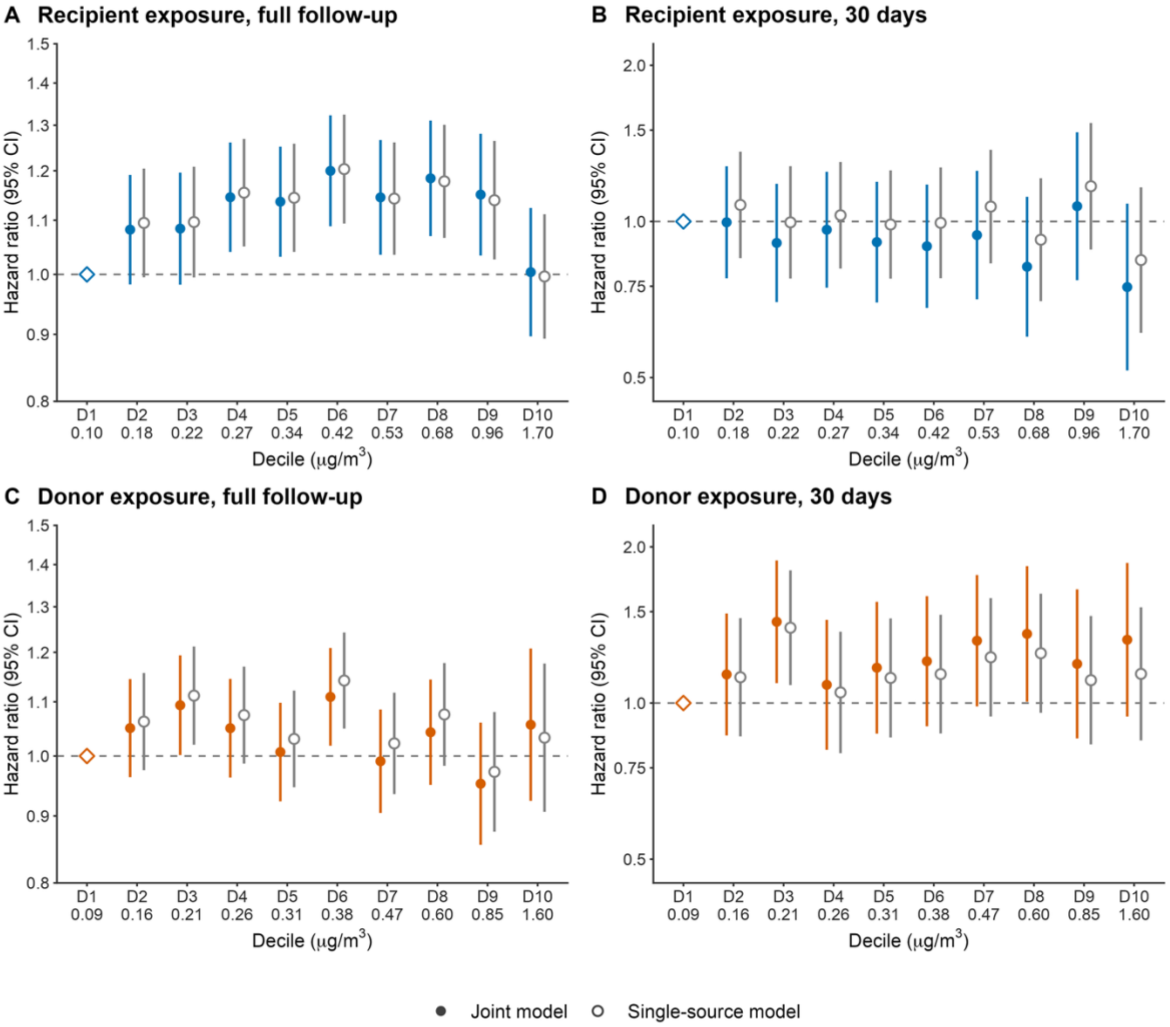


**Figure S5. Joint versus single-source models for wildfire $PM_{2.5}$ and mortality after heart transplant**

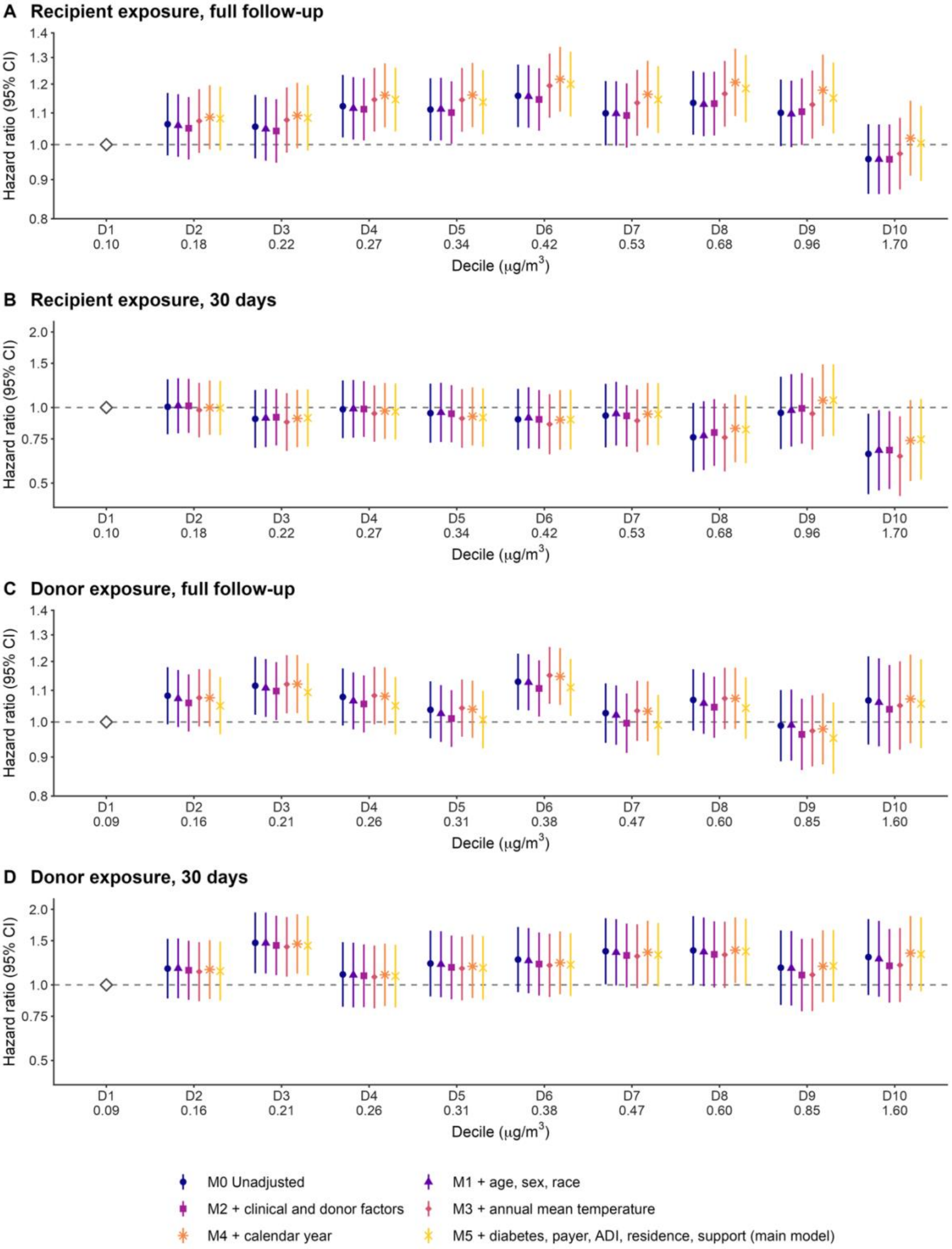


**Figure S6. Sensitivity analysis of wildfire $PM_{2.5}$ and mortality after heart transplant with stepwise covariate adjustment**

Each model adds covariates to the previous one: M1, recipient age, sex and race; M2, recipient body mass index, UNOS status, serum creatinine, total ischemic time, donor age, donor-to-recipient weight ratio, sex mismatch and transplant-center volume; M3, annual mean temperature; M4, calendar year; M5 (main model), diabetes, primary payer, area deprivation index, metropolitan residence, temporary mechanical circulatory support and ventricular assist device at transplant.

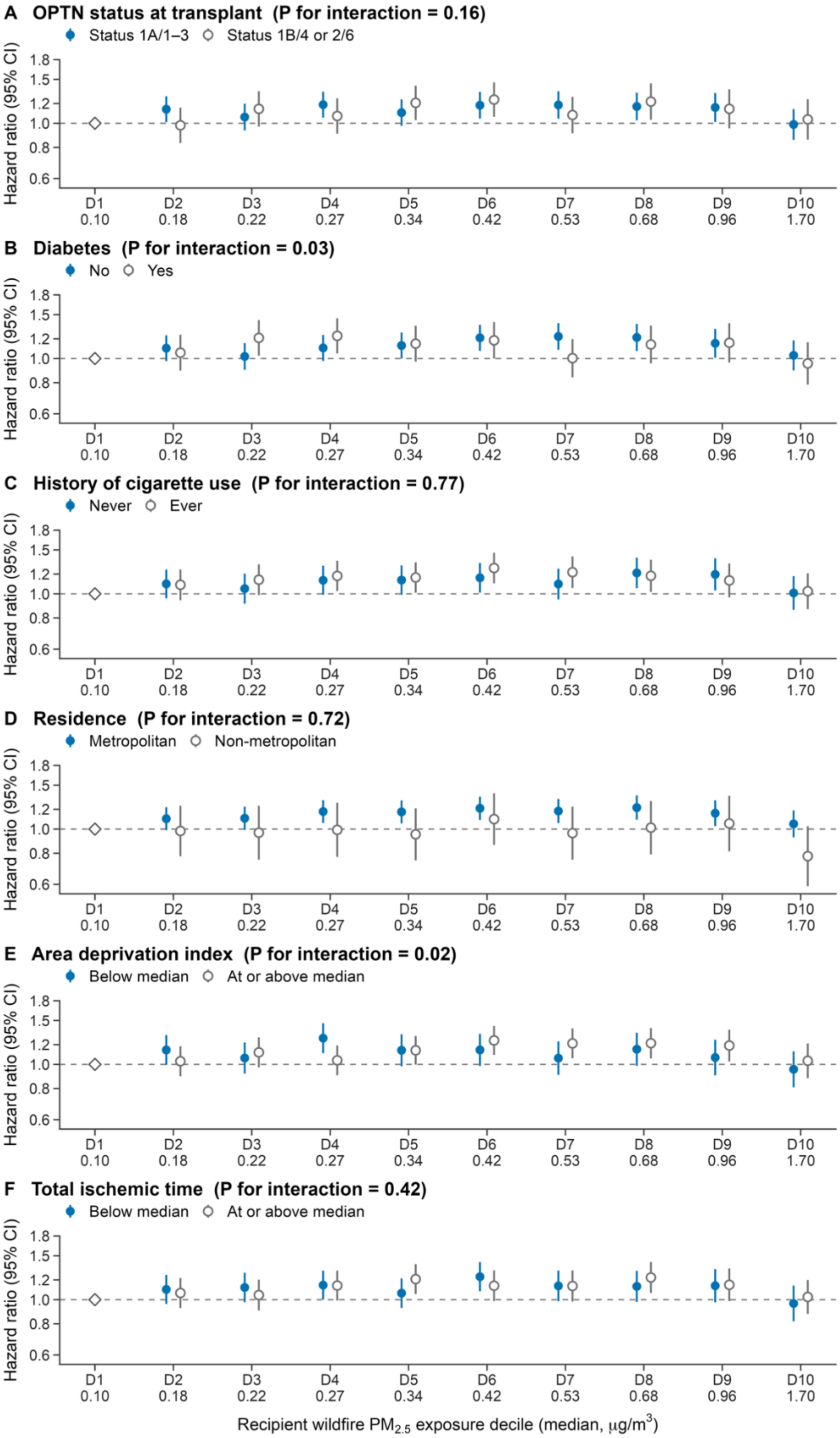


**Figure S7. Recipient wildfire $PM_{2.5}$ and long-term mortality by decile across subgroups**
